# Inter-Valvular Neospace Technique for Sinus Stenting and Frame Separation (IN-STEP) to Prevent Sinus Sequestration During Evolut-in-Evolut Redo Transcatheter Aortic Valve Replacement

**DOI:** 10.64898/2026.12.06.26369802

**Authors:** Cezar Staniloae, Jamie Eridon, Alan Vainrib, Susheel Kodali, Mathew Williams

**Affiliations:** Division of Cardiothoracic Surgery, NYU Langone Health, New York, NY; Division of Cardiology, NYU Langone Health, New York, NY

**Author notes:** **Corresponding author:** Cezar S. Staniloae, MD Structural Heart Program, NYU Langone Health New York, NY 10016. **Disclosures** Cezar S Staniloae, MD - Proctor, Consultant, Medtronic USA Jamie M. Eridon – none Alan F. Vainrib – none Susheel Kodali – Research funding from Medtronic USA, Edwards Lifesciences Mathew R. Williams – consultant Medtronic, research funding from Edwards Lifesciences and Abbott.

**Keywords:** aortic valve, sinus sequestration, heart valve prosthesis implantation, coronary occlusion, transcatheter aortic valve replacement

## Abstract

**Background:** Redo transcatheter aortic valve replacement (TAVR) inside a failed Evolut valve can cause coronary obstruction through sinus sequestration, when the pinned-open index leaflets seal against the sinotubular junction (STJ). Existing strategies modify the leaflets, protect the coronary ostia or alter neoskirt height but do not reliably keep the sinus perfused. We describe the Inter-Valvular Neospace Technique for Sinus Stenting and Frame Separation (IN-STEP).

**Methods:** We reviewed 15 consecutive patients who underwent Evolut-in-Evolut TAVR with IN-STEP at a single center between July 2024 and July 2026, all with a valve-to-aorta distance at the STJ (VTA-STJ) below 4 mm on computed tomography (CT). A coronary stent was passed from the sinus through an index frame cell and anchored between the frames by the second valve. The primary end point was stent placement between the frames without acute sinus sequestration; the secondary end point was death or an ischemic event requiring coronary intervention at 30 days. Inter-frame distance (IFD) was measured on follow-up CT.

**Results:** Mean age was 82.4 years, 73% were women, and mean Society of Thoracic Surgeons Predicted Risk of Mortality was 7.4%. Mean VTA-STJ was 2.4 mm (range 0–3.3 mm) and mean valve-to-coronary distance was 6.6 mm. Twenty-six stents were placed (both sinuses in 11 patients, left only in 3, right only in 1). The primary end point was met in all patients, with no acute sequestration, and no deaths or coronary ischemic events occurred at 30 days. Mean gradient was 10±3 mm Hg, with no moderate or greater paravalvular leak. Mean IFD on follow-up CT was 2.9 mm (range 2.2–3.8 mm).

**Conclusions:** In this initial single-center experience, IN-STEP was feasible and safe for preventing sinus sequestration during high-risk Evolut-in-Evolut TAVR. Larger multicenter studies with longer follow-up are needed to confirm reproducibility, durability of sinus patency, and feasibility of future coronary access.

**WHAT IS KNOWN:**

- Sinus sequestration can cause coronary obstruction during redo TAVR even when the coronary ostium lies clear of the displaced index leaflet, particularly with tall-frame, supra-annular valves and a short distance between the index valve and the STJ.
- Current strategies (leaflet laceration, chimney stenting, and balloon-expandable valve selection) protect the ostium or alter neoskirt height but do not reliably keep the sinus perfused.

**WHAT THE STUDY ADDS:**

- IN-STEP uses the second valve to anchor a stent between the index and redo frames, holding an inflow channel open into the sinus at the STJ while leaving the coronary ostium free.
- In 15 high-risk Evolut-in-Evolut patients, IN-STEP achieved 100% technical success with no acute sinus sequestration and no deaths or coronary ischemic events at 30 days.
- Follow-up CT showed a persistent inter-frame space (mean 2.9 mm) at every protected sinus.

## INTRODUCTION

As TAVR expands to younger and lower-risk patients, a growing number will outlive their first valve and require redo TAVR (TAV-in-TAV).^1,2^ Sinus sequestration is one of the most feared complications of this procedure. In TAV-in-TAV, the second valve pins the index leaflets open and displaces them upward, creating a tubular “neoskirt” along the index frame.^3^

When the top of this neoskirt reaches the sinotubular junction (STJ), it can seal against the aortic wall and close the sinus from the aortic lumen. This is sinus sequestration: coronary inflow is compromised even when the coronary ostium itself lies clear of the displaced leaflet.^3,4^ The risk is greater with supra-annular, tall-frame self-expanding valves such as Evolut, whose leaflets sit high in the frame, and when the distance between the index valve frame and the aortic wall at the level of the STJ (VTA-STJ) is small.^3–5^

Current strategies leave a gap in these patients. Electrosurgical leaflet laceration (BASILICA) is technically demanding in TAV-in-TAV and does not by itself prevent a sinus to be sealed at the STJ.^6,7^ It is limited by index valve commissural alignment and it is also associated with an increased risk of embolic events.^8^ Chimney or snorkel stenting facilitates sinus and coronary flow, but the stent occupies the coronary ostium, which complicates later coronary access and implies long-term dual antiplatelet strategies.^9^ Low implantation of a balloon-expandable valve inside the index self-expanding valve changes the neoskirt plane (NSP) height and relies on leaflet overhang to allow sinus flow.^10^ This strategy comes with an increased risk of ventricular valve migration.

We describe the Inter-Valvular Neospace Technique for Sinus Stenting and Frame Separation (IN-STEP), designed to mitigate the limitations of the prior techniques and keep the sinus itself perfused, and report our initial single-center experience.

## METHODS

### Study Population

We reviewed 15 consecutive patients who underwent Evolut-in-Evolut TAV-in-TAV with IN-STEP at NYU Langone Health between July 2024 and July 2026. All had pre-procedural electrocardiogram-gated cardiac computed tomography (CT). The inclusion criterion was a VTA-STJ below 4 mm, which identifies a narrow neospace at the STJ and a high risk of sinus sequestration. Patients with a valve-to-coronary distance (VTC) of 2 mm or less, indicating risk of direct ostial obstruction, were excluded.

### CT Analysis

VTA-STJ was measured on pre-procedural CT as the distance between the index valve frame and the aortic wall at the level of the STJ.^5^ VTC was measured as the distance between the index valve frame and the coronary ostium. Follow-up CT was performed 30-45 days after the procedure. To quantify the space created by IN-STEP, we measured the inter-frame distance (IFD), defined as the largest distance between the index frame and the redo frame at the respective sinus.

### IN-STEP Technique

The principle of IN-STEP is to hold the index and redo frames apart at the level of the STJ and to push away the top of the respective index leaflet, so that the neoskirt cannot seal against the aortic wall (Figure 1). The procedure has 8 steps; the key steps are shown in Figure 2:

1. **Engage the sinus.** A guide catheter cannulates the respective coronary sinus through the lowest possible frame cell of the index valve.
2. **Wire the coronary artery.** A 0.014-inch wire is placed in the coronary artery, and a guide extension catheter is advanced over the wire into the sinus.
3. **Position the stent in the sinus.** A coronary stent is placed at the bottom of the sinus, protected by the guide extension and the guide catheter.
4. **Position the second valve.** The redo Evolut is brought into the desired position inside the index valve.
5. **Inflate the stent balloon.** The stent balloon is inflated at nominal pressure.
6. **Deploy the valve to 80%.** Deployment of the second Evolut traps the stent between the frames. The stent pushes the neoskirt and the redo frame inward and anchors itself, creating an inter-valvular neospace.
7. **Confirm and release.** Echocardiography confirms preserved wall motion, after which the redo valve is released.
8. **Deflate and remove the stent balloon.** Once coronary perfusion is confirmed, the stent balloon is deflated and removed.

**Figure 1.**
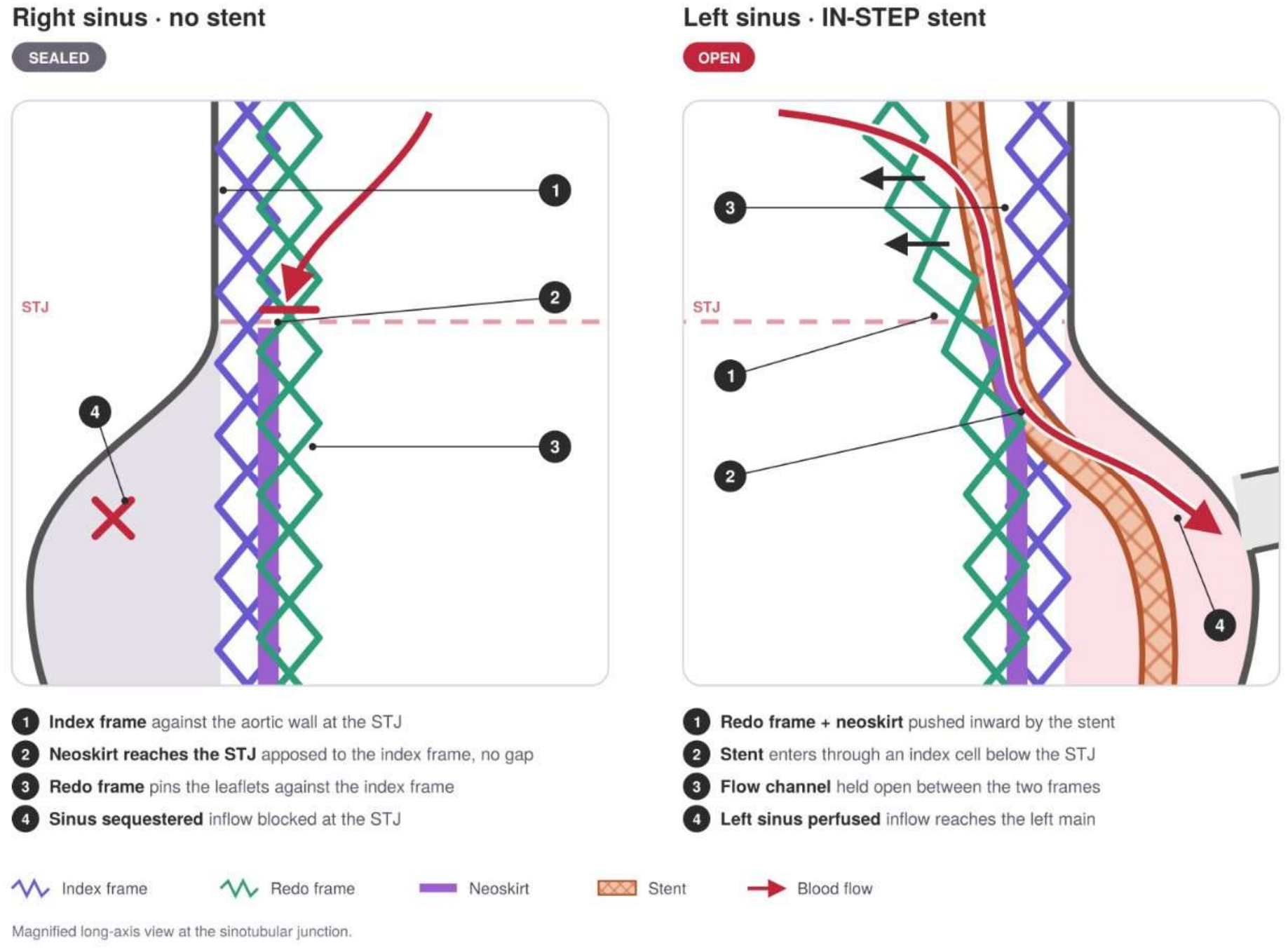
The IN-STEP concept. Magnified long-axis view at the sinotubular junction (STJ). Right sinus, no stent: the index frame lies against the aortic wall at the STJ (1); the neoskirt reaches the STJ, apposed to the index frame with no gap (2); and the redo frame pins the leaflets against the index frame (3), so inflow is blocked at the STJ and the sinus is sequestered (4). Left sinus, IN-STEP stent: the stent enters through an index frame cell below the STJ (2) and pushes the redo frame and neoskirt inward (1), holding a flow channel open between the two frames (3), so the left sinus is perfused and inflow reaches the left main (4). IN-STEP indicates Inter-Valvular Neospace Technique for Sinus Stenting and Frame Separation.

**Figure 2.**
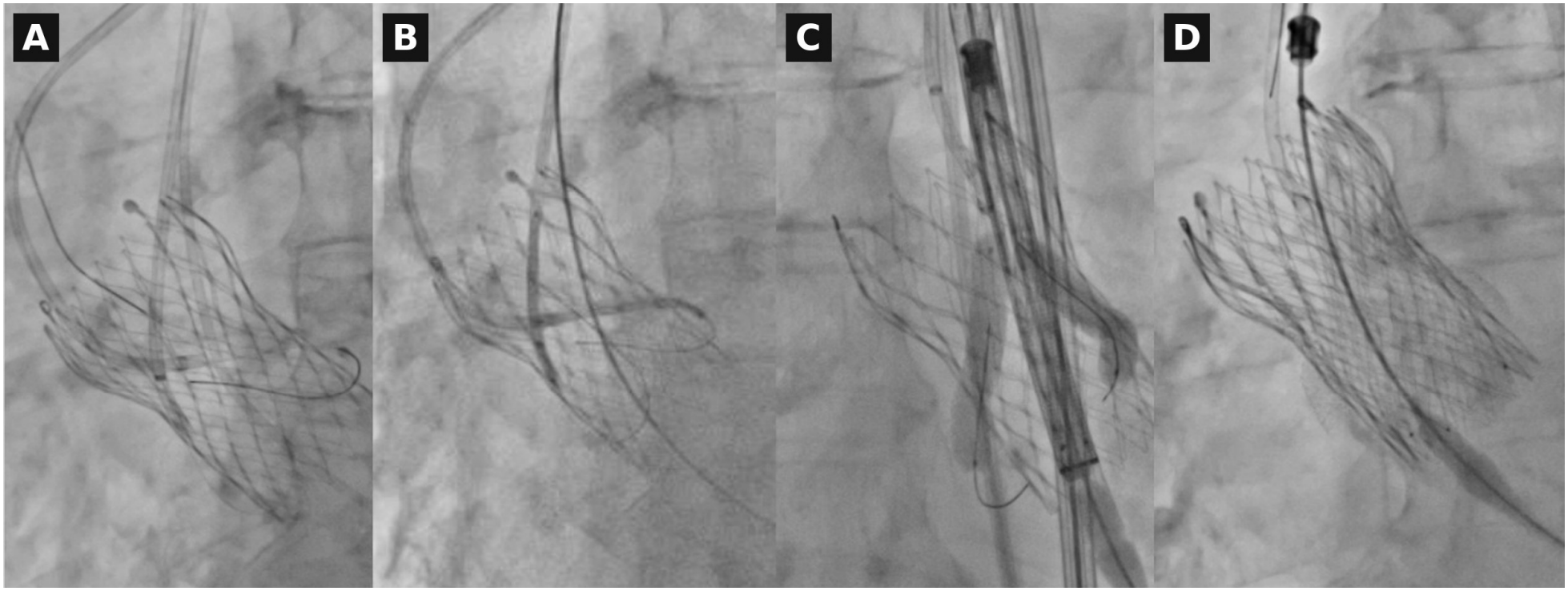
Procedural steps. Fluoroscopy. A, Wires advanced through an index frame cell into the respective sinuses. B, Stents advanced and pre-positioned in the respective sinuses. C, Second Evolut valve delivered at the inflow, with the stents inflated. D, Second Evolut valve released, with the stents held between the two frames.

Stents were 4.0 to 4.5 mm in diameter and 24 to 28 mm in length; stents with high radial force are preferred. In the protected sinus, blood enters through the space held open by the stent.

### End Points and Definitions

The primary end point was successful placement of the stent between the two frames without acute sinus sequestration. Acute sinus sequestration was defined as angiographic loss of sinus filling, new wall motion abnormalities, ischemic electrocardiographic changes immediately after valve release, or need for bailout coronary intervention. The secondary end point was all-cause death or an ischemic event requiring coronary intervention at 30 days. Other clinical outcomes were defined according to the Valve Academic Research Consortium 3 (VARC-3).^11^

### Statistical Analysis

Given the size of the series, analyses were descriptive. Continuous variables are reported as mean with range or mean±SD, and categorical variables as number (percentage).

## RESULTS

### Baseline Characteristics

Baseline characteristics are shown in Table 1. The cohort was elderly and predominantly female, with intermediate surgical risk. Mean VTA-STJ was 2.4 mm (range 0–3.3 mm), well below the 4 mm threshold, while mean VTC was 6.6 mm, confirming that the dominant risk was sinus-level rather than ostial.

**Table 1.**
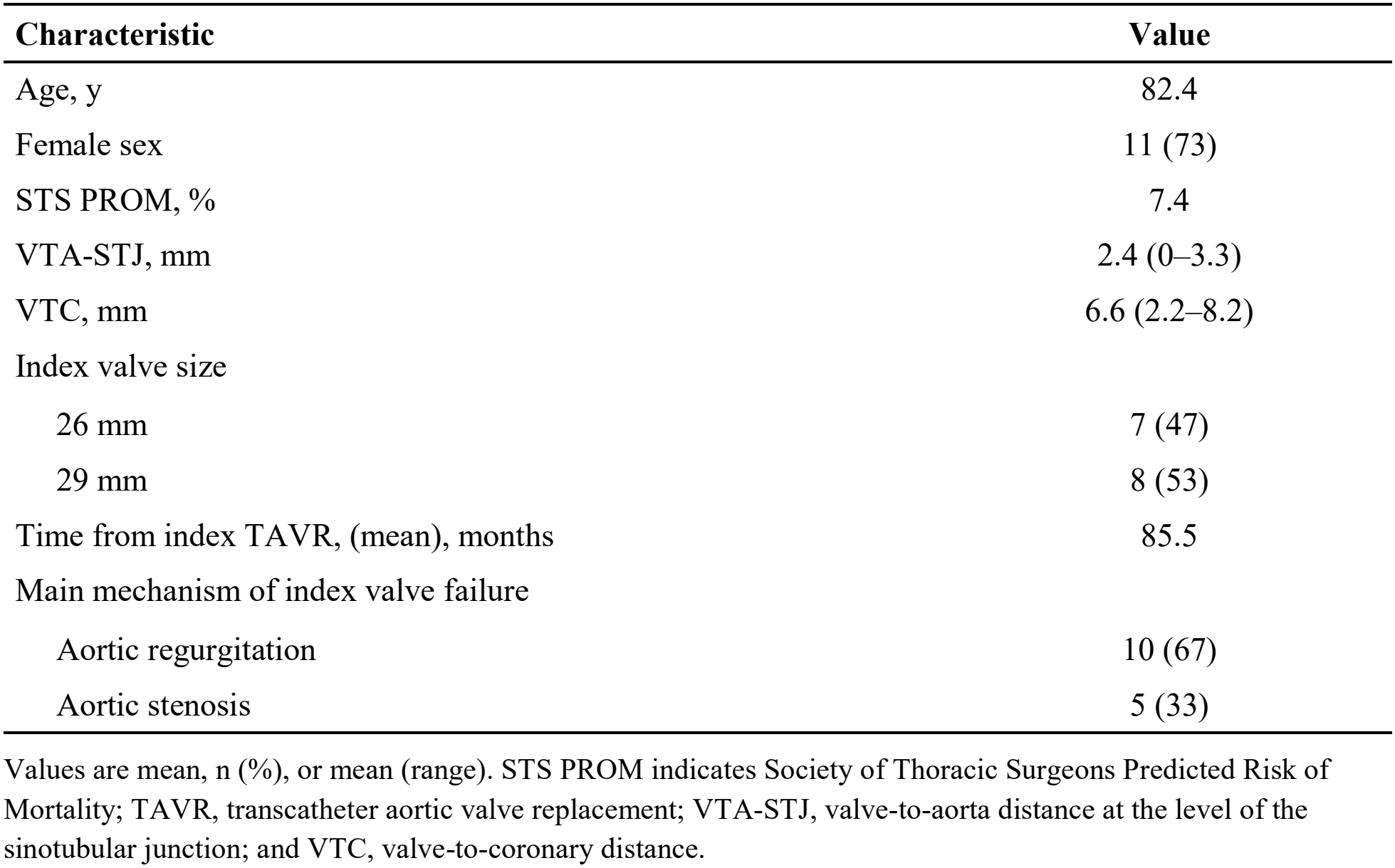
Baseline Characteristics (N=15)

### Procedural and 30-Day Outcomes

The primary end point was met in all 15 patients (100%), with no acute sinus sequestration (Table 2). No patient died or had an ischemic event requiring coronary intervention at 30 days.

**Table 2.** Procedural Results and 30-Day Outcomes (N=15)

| **Outcome** | **Value** |
|---|---|
| Stents placed, total | 26 |
| Both sinuses protected | 11 (73) |
| Left sinus only | 3 (20) |
| Right sinus only | 1 (7) |
| Technical success (primary end point) | 15 (100) |
| Acute sinus sequestration | 0 |
| Death at 30 d | 0 |
| Ischemic event requiring coronary intervention at 30 d | 0 |
| Post-procedural mean gradient, mm Hg | 10±3 |
| Moderate or greater paravalvular leak | 0 |
| Other VARC-3 complications (stroke, major bleeding, vascular, pacemaker) | 0 |

Values are n, n (%), or mean±SD. VARC-3 indicates Valve Academic Research Consortium 3.

A total of 26 stents were placed. Both sinuses were protected in 11 patients (73%), the left sinus alone in 3 (20%), and the right sinus alone in 1 (7%). The left coronary sinus was protected in 14 of 15 patients (93%) and the right in 12 of 15 (80%). The 4 patients who required single-sinus protection had adequate VTA-STJ in the opposite sinus. Mean post-procedural gradient was 10±3 mm Hg, with no moderate or greater paravalvular leak and no other VARC-3 complications.

### Follow-Up CT

On follow-up CT, VTC and VTA-STJ were unchanged. In the 26 protected sinuses, mean IFD was 2.9 mm (range 2.2–3.8 mm). A representative patient with an initial VTA-STJ of 0 mm is shown in Figure 3. These measurements support persistence of the IN-STEP effect at short-term follow-up and are consistent with the clinical outcomes.

**Figure 3.**
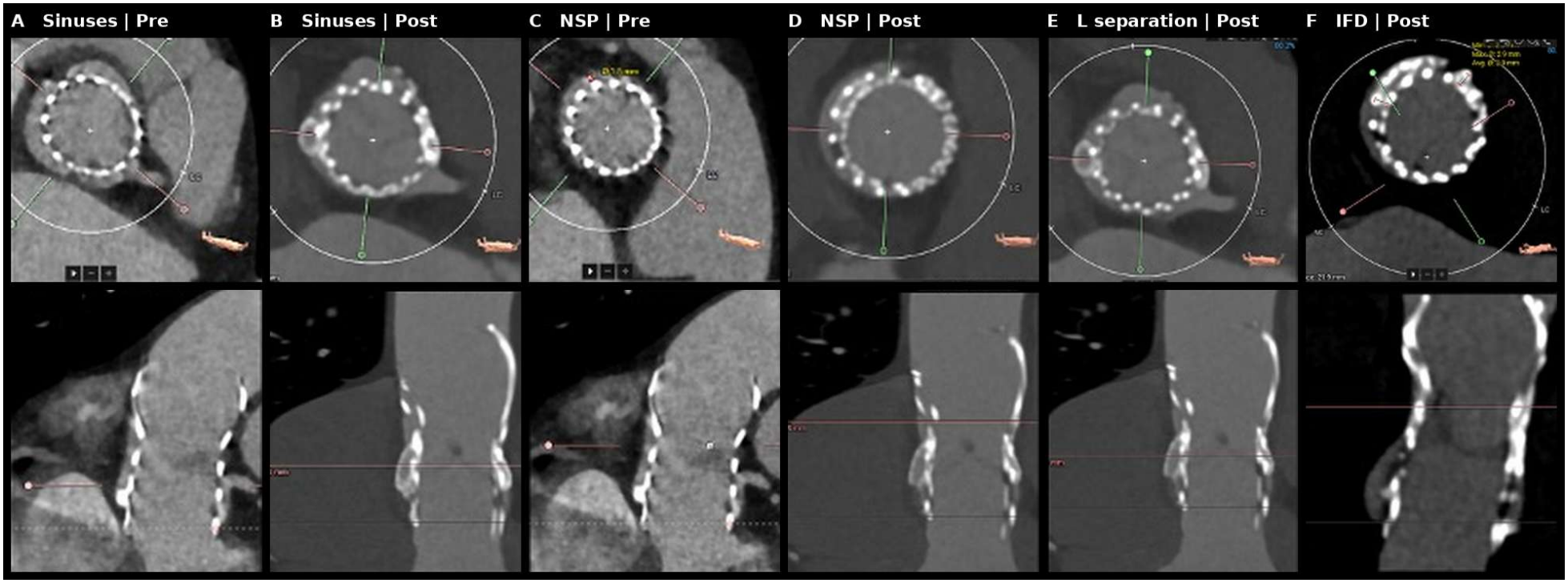
Pre-procedural and post–IN-STEP computed tomography. Short-axis (top) and stretched-vessel long-axis (bottom) views in a representative patient. A and B, Level of the sinuses before (A) and after (B) IN-STEP. C and D, Neoskirt plane before (C) and after (D) IN-STEP. E, Separation of the index and redo frames at the left sinus after IN-STEP. F, Measurement of the inter-frame distance after IN-STEP. Before the procedure, VTA-STJ was 0 mm at the left and 1.5 mm at the right sinus. After IN-STEP, VTC and VTA-STJ were unchanged, with an IFD of 3 mm at the right and 2.2 mm at the left protected sinus. Across the 26 protected sinuses, mean IFD was 2.9 mm (range 2.2–3.8 mm). IFD indicates inter-frame distance; IN-STEP, Inter-Valvular Neospace Technique for Sinus Stenting and Frame Separation; NSP, neoskirt plane; VTA-STJ, valve-to-aorta distance at the level of the sinotubular junction; and VTC, valve-to-coronary distance.

## DISCUSSION

IN-STEP was feasible in all 15 high-risk Evolut-in-Evolut patients, with no acute sinus sequestration and no early coronary ischemic events. To our knowledge, this is the first description of a technique that places a stent from the respective sinus between the frames of the 2 valves to keep sinus flow open.

The technique addresses a specific mechanism. Sinus sequestration depends on the height of the neoskirt relative to the STJ, not on the distance between the leaflet and the coronary ostium.^3,5^ In our cohort, mean VTC was 6.6 mm, a distance considered very safe from direct obstruction, while mean VTA-STJ was only 2.4 mm (range 0–3.3 mm). Moreover, the 6 sinuses with practically no expected room for blood flow (VTA-STJ=0 mm) were kept open by IN-STEP, with no acute or 30-day sequestration.

IN-STEP differs from existing options in three ways. First, the stent sits in the sinus rather than in the coronary ostium, as it does with chimney stenting.^9^ Second, the stent pushes away the respective leaflet, so electrosurgical leaflet laceration is not required; laceration may be unreliable when the leaflets are fixed between two frames.^7^ Third, because the stent is placed before full valve deployment, sinus sequestration can be assessed before the valve is released, and the procedure can be reversed if signs of ischemia occur.

Open questions remain. The stent crosses an index frame cell and runs between two metal frames, so its long-term deformation and interaction with the frames are unknown. Whether the inter-valvular channel allows later selective coronary engagement also needs study. Finally, the 4 mm VTA-STJ threshold is arbitrary and has not been validated against outcomes.

### Limitations

This is a small, retrospective, single-center series without a control group, and clinical outcomes were limited to 30 days. Only Evolut-in-Evolut procedures were included, since a balloon-expandable valve would crush the stent and prevent frame separation. Patients at high risk of direct ostial obstruction (VTC ≤2 mm) were excluded. Coronary re-access after IN-STEP and long-term stent durability were not evaluated.

### Conclusions

In this initial single-center experience, IN-STEP was feasible and safe for preventing sinus sequestration during high-risk Evolut-in-Evolut TAV-in-TAV. A spacer stent anchored between the index and redo frames preserved sinus perfusion in all patients, with no acute sequestration and no deaths or coronary ischemic events at 30 days. Larger multicenter studies with longer follow-up are needed to confirm reproducibility, durability of sinus patency, and feasibility of future coronary re-access.

## Data Availability

All data included in the manuscript is available upon request

## NONSTANDARD ABBREVIATIONS AND ACRONYMS

BASILICA: bioprosthetic or native aortic scallop intentional laceration to prevent iatrogenic coronary artery obstruction
CT: computed tomography
IFD: inter-frame distance
IN-STEP: Inter-Valvular Neospace Technique for Sinus Stenting and Frame Separation
NSP: neoskirt plane
STJ: sinotubular junction
TAV: transcatheter aortic valve
TAVR: transcatheter aortic valve replacement
VARC-3: Valve Academic Research Consortium 3
VTA-STJ: valve-to-aorta distance at the level of the sinotubular junction
VTC: valve-to-coronary distance

## REFERENCES

1. Landes U, Webb JG, De Backer O, Sondergaard L, Abdel-Wahab M, Crusius L, Kim WK, Hamm C, Buzzatti N, Montorfano M, et al. Repeat transcatheter aortic valve replacement for transcatheter prosthesis dysfunction. J Am Coll Cardiol. 2020;75:1882–1893. doi: 10.1016/j.jacc.2020.02.051

2. Tarantini G, Sathananthan J, Fabris T, Landes U, Bapat VN, Khan JM, Nai Fovino L, Zaid S, Van Mieghem NM, Latib A, et al. Transcatheter aortic valve replacement in failed transcatheter bioprosthetic valves. JACC Cardiovasc Interv. 2022;15:1777–1793. doi: 10.1016/j.jcin.2022.07.035

3. Ochiai T, Oakley L, Sekhon N, Komatsu I, Flint N, Kaewkes D, Yoon SH, Raschpichler M, Patel V, Tiwana R, et al. Risk of coronary obstruction due to sinus sequestration in redo transcatheter aortic valve replacement. JACC Cardiovasc Interv. 2020;13:2617–2627. doi: 10.1016/j.jcin.2020.09.022

4. Forrestal BJ, Case BC, Yerasi C, Shea C, Torguson R, Zhang C, Ben-Dor I, Deksissa T, Ali S, Satler LF, et al. Risk of coronary obstruction and feasibility of coronary access after repeat transcatheter aortic valve replacement with the self-expanding Evolut valve: a computed tomography simulation study. Circ Cardiovasc Interv. 2020;13:e009496. doi: 10.1161/CIRCINTERVENTIONS.120.009496

5. Grubb KJ, Shekiladze N, Spencer J, Perdoncin E, Tang GHL, Xie J, Lisko J, Zhingre Sanchez J, Lucas LM, Sathananthan J, et al. Feasibility of redo-TAVI in self-expanding Evolut valves: a CT analysis from the Evolut Low Risk Trial substudy. EuroIntervention. 2023;19:e330–e339. doi: 10.4244/EIJ-D-22-01125

6. Khan JM, Dvir D, Greenbaum AB, Babaliaros VC, Rogers T, Aldea G, Reisman M, Mackensen GB, Eng MHK, Paone G, et al. Transcatheter laceration of aortic leaflets to prevent coronary obstruction during transcatheter aortic valve replacement: concept to first-in-human. JACC Cardiovasc Interv. 2018;11:677–689.

7. Khan JM, Bruce CG, Babaliaros VC, Greenbaum AB, Rogers T, Lederman RJ. TAVR roulette: caution regarding BASILICA laceration for TAVR-in-TAVR. JACC Cardiovasc Interv. 2020;13:787–789. doi: 10.1016/j.jcin.2019.10.010

8. Khan JM, Greenbaum AB, Babaliaros VC, Rogers T, Eng MH, Paone G, Leshnower BG, Reisman M, Satler L, Waksman R, et al. The BASILICA trial: prospective multicenter investigation of intentional leaflet laceration to prevent TAVR coronary obstruction. JACC Cardiovasc Interv. 2019;12:1240–1252. doi: 10.1016/j.jcin.2019.03.035

9. Mercanti F, Rosseel L, Neylon A, Bagur R, Sinning JM, Nickenig G, Grube E, Hildick-Smith D, Tavano D, Wolf A, et al. Chimney stenting for coronary occlusion during TAVR: insights from the Chimney Registry. JACC Cardiovasc Interv. 2020;13:751–761. doi: 10.1016/j.jcin.2020.01.227

10. Akodad M, Sellers S, Landes U, Meier D, Tang GHL, Gada H, Rogers T, Caskey M, Rutkin B, Puri R, et al. Balloon-expandable valve for treatment of Evolut valve failure: implications on neoskirt height and leaflet overhang. JACC Cardiovasc Interv. 2022;15:368–377. doi: 10.1016/j.jcin.2021.12.021

11. VARC-3 Writing Committee; Généreux P, Piazza N, Alu MC, Nazif T, Hahn RT, Pibarot P, Bax JJ, Leipsic JA, Blanke P, Blackstone EH, et al. Valve Academic Research Consortium 3: updated endpoint definitions for aortic valve clinical research. J Am Coll Cardiol. 2021;77:2717–2746. doi: 10.1016/j.jacc.2021.02.038

